# Scaling an adherence prediction model and peer outreach for video-based exposure therapy for obsessive-compulsive disorder

**DOI:** 10.64898/2026.12.29.26371629

**Authors:** Xuying Zheng, Andreas Rhode, Reza Mohideen, Patrick B. McGrath, Stephen M. Smith, Jamie D. Feusner

## Abstract

Nonadherence limits the effectiveness of exposure and response prevention for obsessive-compulsive disorder (OCD). We retrospectively evaluated machine-learning–guided peer-support outreach in a video-based exposure and response prevention program. A model was developed using N=43,333 patients’ data to predict risk of nonadherence to attending at least 12 sessions within the first 17 weeks. Classification accuracy was 74.3%, with 53.9% sensitivity and 64.2% precision for nonadherence. Implementation outcomes were retrospectively evaluated in N=3,108 patients who initiated treatment. At-risk patients who were contacted and engaged with outreach completed the most sessions (mean, 16.7; 95% CI [15.8, 17.6]), followed by those at-risk who were contacted but not engaged (15.2; 95% CI [14.7, 15.6]), those identified as not at-risk (10.8; 95% CI [10.2, 11.4]), and at-risk patients not contacted (7.7; 95% CI [6.6, 8.7]). Both contacted groups showed more than two-fold greater improvements in OCD severity, quality of life, and disability than the not-contacted group. These observational findings suggest that targeted outreach is associated with therapy attendance and clinical improvements.

## Introduction

Obsessive-compulsive disorder (OCD) is a typically chronic and impairing psychiatric disorder characterized by intrusive, unwanted obsessions and repetitive compulsive behaviors performed to reduce distress or prevent feared outcomes ^1^. Lifetime prevalence is estimated at 4.1% with a 12-month prevalence at 3.0%, in a recent large, worldwide survey ^2^. OCD is associated with substantial functional impairment, with U.S. epidemiological data showing that approximately half of adults with past-year OCD experience serious impairment and report an average of 45.7 days out of role annually ^3^. Exposure and response prevention (ERP), a specialized form of cognitive-behavioral therapy, is considered a first-line psychological treatment for OCD. ERP helps individuals gradually confront feared situations, thoughts, or sensations while resisting compulsive responses, thereby reducing avoidance and weakening the association between obsessions and compulsions over time. Despite its strong evidence base ^4^, successful ERP requires consistent practice, therapeutic guidance, and sustained motivation, in addition to dedicated time and, often, financial resources, all of which can make it difficult for many patients to remain in treatment.

Although ERP is one of the most effective treatments for OCD, its benefits depend heavily on patients remaining engaged long enough to receive an adequate “dose” of therapy sessions as well as exposure practice between sessions. In the context of ERP, “adherence” may include attending and completing scheduled therapy sessions, actively participating in exposure exercises, resisting compulsive responses, and/or completing assigned exposure and response prevention practice between sessions. Adherence during concentrated ERP has been found to be significantly associated with OCD symptoms and functioning outcomes ^5–9^. Early dropout or non-adherence can therefore substantially weaken the real-world effectiveness of ERP. In the present study, adherence was evaluated specifically in terms of therapy-session attendance.

Given that ERP outcomes depend not only on treatment availability but also on sustained engagement centered on therapy session attendance, adjunctive strategies that support adherence may be especially important. Peer support represents one such strategy, as peers could help patients remain connected to treatment during moments of distress, uncertainty, or avoidance. Peers may support ERP treatment by addressing several interpersonal and motivational barriers that commonly arise during exposure-based work. First, peers with lived OCD and ERP experience can help build rapport and increase trust in the treatment process by offering credible examples of recovery, making ERP feel more attainable for individuals who may be uncertain about treatment outcomes ^10,11^. Second, peer support may help patients tolerate the fear and distress associated with exposures and promote completion of between-session homework ^12^. Third, peers may help patients feel seen, valued, and personally understood, which may enhance the perceived relevance of treatment ^11^. While these elements are part of a solid therapeutic alliance between patient and therapist, patients might feel more comfortable discussing some issues with peer support members.

Some OCD-specific examples of this include doubts about the therapist, concerns that things they could say in a therapy session might emotionally harm the therapist, or that their “taboo” obsessional thoughts might be misinterpreted as posing actual threats to others. Further, peer support may be particularly important in-between session care, where patients may otherwise feel isolated while practicing ERP outside therapy sessions.

NOCD is a specialized digital mental health provider that delivers ERP through live one-on-one video teletherapy with licensed and trained therapists, app-based therapy tools, between-session messaging, and community and peer-support components. Real-world outcome studies have demonstrated the scalability and effectiveness of this model in large treated cohorts, including adults and children/adolescents with OCD. Among adults, NOCD treatment was associated with a 43.4% mean reduction in OCD symptoms, while children and adolescents showed a 38.5% median reduction in symptoms by weeks 13–17 ^13,14^. As part of this care model, NOCD incorporates peer support through “Member Advocates,” non-clinical peer support paid staff with lived experience of OCD who have successfully completed ERP treatment. Member Advocates, while not providing clinical treatment, work with patients before and during ERP to build rapport, provide education, address treatment-related concerns, and encourage continued engagement in care. Member Advocates receive supervision from licensed clinicians when needed, and are trained to avoid providing reassurance that could reinforce compulsive behaviors. Drawing on their own experience and training, Member Advocates help patients understand the distress that can arise during ERP and support patients who feel uncomfortable, discouraged, or uncertain about continuing treatment. Given this role in supporting early engagement and addressing barriers to care, previous work evaluated a targeted peer-support intervention within a virtual ERP program for OCD, in which patients at elevated risk for non-adherence were identified using a predictive model and contacted by Member Advocates with lived experience of OCD and ERP ^15^. High-risk patients who engaged with peer support were found to have completed more therapy hours in active treatment and showed greater reductions in OCD symptoms than those who were contacted but did not engage. However, as NOCD has greatly scaled its treatment since then (allowing the model-development sample in the present study to be approximately three times the size of the sample of 13,809 patients used to develop the previous model), and several years have passed, there may have been subtle shifts in patient, therapist, and treatment characteristics, necessitating reevaluation of clinical effectiveness, and potential for bias, of previous predictive models and support procedures. Thus, additional work is needed to evaluate whether model-guided peer support can be implemented at a larger scale using improved predictive modeling while also assessing potential model bias across patient subgroups. The current study extends this prior work by using a substantially larger clinical sample, developing and applying a more accurate predictive model to identify patients at risk for non-adherence, and explicitly evaluating associations with number of sessions attended and clinical outcomes, as well as model bias across demographic, treatment-history, and clinical subgroups.

## Materials and Methods

### Patients

This retrospective observational analysis included patients treated at NOCD between January 2023 and February 2026. NOCD is a digital behavioral health program that provides one-on-one exposure and response prevention (ERP) teletherapy with trained therapists across all 50 U.S. states, Canada, Australia, the U.K., and other countries. Patients entered care through self-referral or referral from their health plans, and completed diagnostic assessments conducted by licensed clinical psychotherapists trained in OCD assessment and ERP. The assessment included a comprehensive clinical evaluation and a standardized, semistructured diagnostic interview using the Diagnostic Interview for Anxiety, Mood, and Obsessive-Compulsive and Related Neuropsychiatric Disorders (DIAMOND). Patients evaluated in this analysis met DIAMOND criteria for OCD, consistent with DSM-5 criteria, as their primary disorder. The analysis included children, adolescents, and adults, some of whom were also concurrently taking medications. Complete demographic characteristics are presented in Table 1.

**Table 1.**
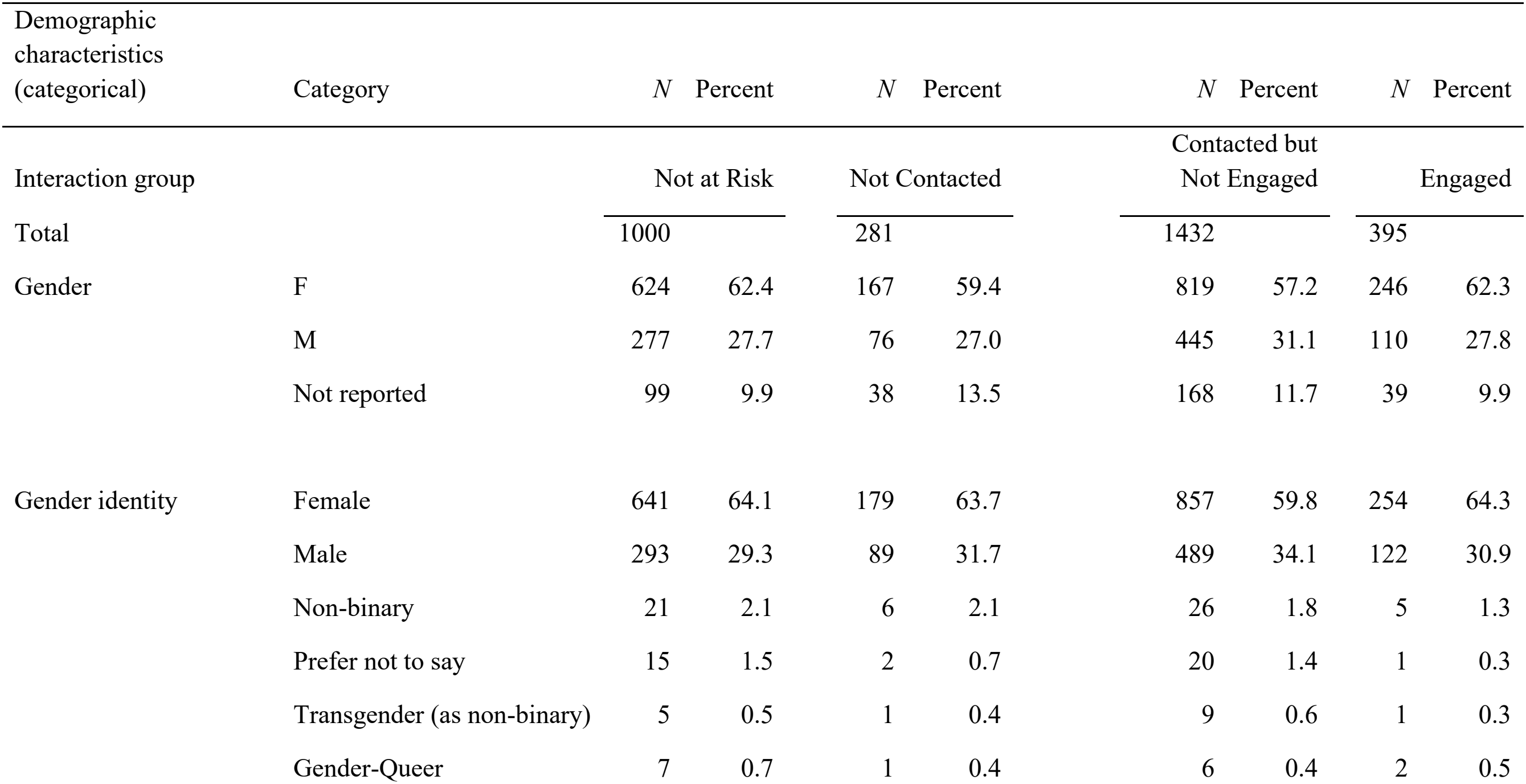
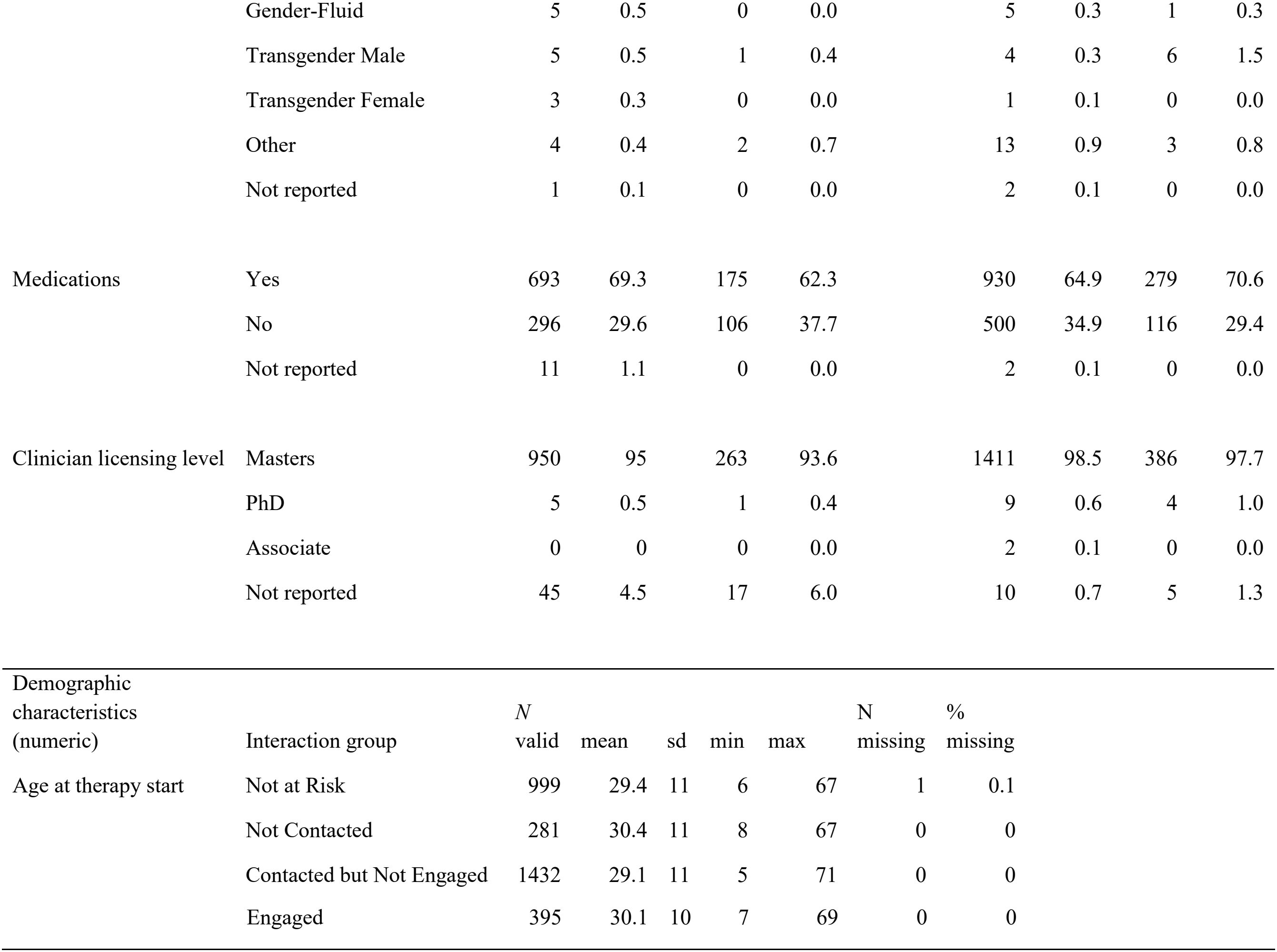
Patient demographics by interaction category. Interaction categories were defined retrospectively based on model-predicted risk and peer-support messaging status: Not at Risk, patients not identified as high risk by the prediction model; Not Contacted, high-risk patients who were not contacted because of Member Advocate capacity limits; Contacted but Not Engaged, high-risk patients who were contacted but did not reply or engage; and Engaged, high-risk patients who were contacted and engaged in follow-up messaging. Age at therapy start, gender, gender identity, and medication history were self-reported.

| Demographic characteristics (categorical) | Category | *N* | Percent |  | *N* | Percent |  | *N* | Percent | *N* | Percent |
|---|---|---|---|---|---|---|---|---|---|---|---|
| Interaction group |  | Not at Risk |  |  | Not Contacted |  |  | Contacted but Not Engaged |  | Engaged |  |
| Total |  | 1000 |  |  | 281 |  |  | 1432 |  | 395 |  |
| Gender | F | 624 | 62.4 |  | 167 | 59.4 |  | 819 | 57.2 | 246 | 62.3 |
|  | M | 277 | 27.7 |  | 76 | 27.0 |  | 445 | 31.1 | 110 | 27.8 |
|  | Not reported | 99 | 9.9 |  | 38 | 13.5 |  | 168 | 11.7 | 39 | 9.9 |
| Gender identity | Female | 641 | 64.1 |  | 179 | 63.7 |  | 857 | 59.8 | 254 | 64.3 |
|  | Male | 293 | 29.3 |  | 89 | 31.7 |  | 489 | 34.1 | 122 | 30.9 |
|  | Non-binary | 21 | 2.1 |  | 6 | 2.1 |  | 26 | 1.8 | 5 | 1.3 |
|  | Prefer not to say | 15 | 1.5 |  | 2 | 0.7 |  | 20 | 1.4 | 1 | 0.3 |
|  | Transgender (as non-binary) | 5 | 0.5 |  | 1 | 0.4 |  | 9 | 0.6 | 1 | 0.3 |
|  | Gender-Queer | 7 | 0.7 |  | 1 | 0.4 |  | 6 | 0.4 | 2 | 0.5 |
|  | Gender-Fluid | 5 | 0.5 |  | 0 | 0.0 |  | 5 | 0.3 | 1 | 0.3 |
|  | Transgender Male | 5 | 0.5 |  | 1 | 0.4 |  | 4 | 0.3 | 6 | 1.5 |
|  | Transgender Female | 3 | 0.3 |  | 0 | 0.0 |  | 1 | 0.1 | 0 | 0.0 |
|  | Other | 4 | 0.4 |  | 2 | 0.7 |  | 13 | 0.9 | 3 | 0.8 |
|  | Not reported | 1 | 0.1 |  | 0 | 0.0 |  | 2 | 0.1 | 0 | 0.0 |
| Medications | Yes | 693 | 69.3 |  | 175 | 62.3 |  | 930 | 64.9 | 279 | 70.6 |
|  | No | 296 | 29.6 |  | 106 | 37.7 |  | 500 | 34.9 | 116 | 29.4 |
|  | Not reported | 11 | 1.1 |  | 0 | 0.0 |  | 2 | 0.1 | 0 | 0.0 |
| Clinician licensing level | Masters | 950 | 95 |  | 263 | 93.6 |  | 1411 | 98.5 | 386 | 97.7 |
|  | PhD | 5 | 0.5 |  | 1 | 0.4 |  | 9 | 0.6 | 4 | 1.0 |
|  | Associate | 0 | 0 |  | 0 | 0.0 |  | 2 | 0.1 | 0 | 0.0 |
|  | Not reported | 45 | 4.5 |  | 17 | 6.0 |  | 10 | 0.7 | 5 | 1.3 |
| Demographic characteristics (numeric) | Interaction group | *N* valid | mean | sd | min | max | N missing | % missing |  |  |  |
| Age at therapy start | Not at Risk | 999 | 29.4 | 11 | 6 | 67 | 1 | 0.1 |  |  |  |
|  | Not Contacted | 281 | 30.4 | 11 | 8 | 67 | 0 | 0 |  |  |  |
|  | Contacted but Not Engaged | 1432 | 29.1 | 11 | 5 | 71 | 0 | 0 |  |  |  |
|  | Engaged | 395 | 30.1 | 10 | 7 | 69 | 0 | 0 |  |  |  |

### Prediction Model Development

A prediction model was developed to identify patients at risk for non-adherence to ERP treatment. The training set included 43,333 patients treated at NOCD between January 2023 and October 2025. The response variable was treatment adherence, defined as a binary outcome indicating whether a patient completed at least 12 therapy sessions within the first 17 weeks after their first completed session. Variables that were entered as candidate predictors were drawn from information collected from the time the patient registered at NOCD through the third week after the first visit, to capture baseline characteristics of patients and the therapists to whom they were assigned, and behaviours occurring early in treatment that might signify disruptions in treatment engagement. Candidate predictors were identified through a combination of clinical expertise, data availability, and data-driven evaluation. Variables were first drawn from routinely collected member-, clinician-, and interaction-level records and screened for clinical relevance by an OCD treatment expert (JDF), with review by a second OCD treatment expert (PM) to reach consensus. The model’s predictor features can be categorized into four broad categories: (1) baseline clinical and demographic characteristics of the patient, including baseline clinical scores of symptom severity and demographic characteristics. (2) early treatment engagement and response features, which were included to reflect initial participation in care of the patient, such as completed visits and session hours, scheduling frequency, and phone application usage. (3) Therapist-level features describe the therapist assigned to the patient, including therapist demographics, license level, overall caseload, and performance evaluation metrics. These performance metrics included therapist-level summaries of outcomes among patients treated by that therapist, such as the number of patients who achieved and maintained clinically meaningful improvement during the therapist’s tenure at NOCD, computed using only patients treated prior to the index patient’s first session. (4) Interaction-based features were included to capture early communication signals between the patient, therapist, and care management team. A natural language processing system was used to analyze chat messages and flag communications indicating potential barriers or concerns during treatment. These flags identified issues such as concerns about the treatment process, financial difficulties, scheduling challenges, ambivalence about continuing care, or other factors that could interfere with sustained engagement.

Candidate models were implemented using Python, including algorithms from scikit-learn and XGBoost, and the Google Vertex AI platform. Both classification and regression models were evaluated because they captured complementary, clinically-relevant aspects of adherence. Classification models directly used the binary adherence outcome, defined using the treatment program’s current clinical goal of completion of at least 12 sessions within 17 weeks. Regression models used the number of sessions completed by week 17 as the response variable, providing a continuous measure of treatment exposure. For a clinically-actionable interpretation of the regression results, predicted session counts were then evaluated using 12 sessions as the threshold for adherence versus non-adherence. Modeling session counts with regression also facilitated the subgroup bias evaluation described below, because predicted and observed numbers of visits could be compared directly on the same scale. Classification and regression approaches were therefore both evaluated, and the final model was selected based on cross-validated performance. A full list of models and performances is in Table S1. Five-fold cross-validation was conducted to find the model with the optimal prediction accuracy. CatBoost regression was selected as the algorithm for the final model because it achieved one of the highest cross-validation prediction accuracies (0.75) while maintaining efficient training performance.

### Model Bias Evaluation

To assess whether prediction errors were systematically larger or directionally different for specific patient subgroups, model bias was evaluated across demographic, concurrent treatment, and severity/duration of illness. Specific subgroups included gender, age, geographic region, medication background, self-reported years with OCD, and baseline OCD severity. For each subgroup, the mean predicted number of visits and the mean observed number of visits by week 17 among patients in the training dataset who belonged to that subgroup were calculated. Group-level bias was then calculated as the mean predicted visits minus the mean observed visits. Positive values indicated that the model overpredicted treatment exposure for that subgroup, whereas negative values indicated that the model underpredicted treatment exposure.

### Peer Support Intervention

The peer support intervention has been described previously by Murphy et al. (2023). Briefly, members identified as at-risk from the prediction model, and therefore potentially benefiting from additional support, were messaged up to session 12 and offered outreach from trained peer support specialists with lived experience of OCD and ERP treatment. Peer support was delivered alongside clinician-led ERP and was intended as a low-touch means to encourage treatment engagement, normalize the difficulty of exposure practice, and help members remain connected to care between therapy sessions. “Engagement” with peer support was defined as the member responding to or interacting with the peer outreach. A message is sent as ‘Hi [patient name]! We wanted to check in to see how your therapy experience is going so far. It looks like you have had [number] sessions and have [number] more scheduled which is great to see. We have been through NOCD Therapy previously so we understand this process. Do you have any questions or concerns at this time? Happy to help!’. If the patient was unresponsive to the initial outreach, an additional message was sent as ‘Hi again, [patient name]! One more thing I wanted to share with you that may be helpful in your NOCD journey - many members find our free support groups a key piece of their recovery journey with access to useful tips & resources as well as a sense of community. There are over 25+ different groups to join including self compassion, managing OCD, multiple subtypes and even relapse prevention. Feel free to explore and join groups here [link of support groups]’. Members who responded continued communicating with a Member Advocate based on their questions and needs.

### Real-World Evaluation of Model-Guided Peer Support Outreach

To evaluate the model in a real-world implementation setting, we examined members who initiated treatment between November 2025 and February 2026 (the implementation evaluation cohort). At data extraction, we included members for whom there had been at least 17 weeks of potential follow-up since treatment initiation; actual treatment duration varied. This cohort was entirely independent of the model-development cohort, with no members overlapping with the training data. Members were categorized retrospectively into four mutually exclusive groups based on model-predicted adherence risk and subsequent outreach engagement: (1) members who were not identified as at risk and were not contacted (Not at risk), (2) members who were identified as at risk but were not contacted because of Member Advocate capacity limits (Not contacted), (3) members who were identified as at risk and contacted but did not engage with the outreach (Contacted and not engaged), and (4) members who were identified as at risk, contacted, and engaged with the outreach (Contacted and engaged). All eligible members in the two contacted groups were included, whereas members in the Not at Risk and Not Contacted groups were randomly sampled from their respective eligible populations to obtain group sizes that were manageable for analysis and more balanced relative to the contacted groups, while preserving the representativeness of each eligible population. Member demographics are presented in Table 1. Because outreach and engagement were not randomly assigned, comparisons were interpreted as associations rather than causal effects of peer support.

The primary analysis evaluated cumulative treatment session attendance. Cumulative completed sessions were calculated at approximately 17 weeks (119 days) after the first appointment.

The secondary analysis was clinical outcomes, also at approximately 17 weeks after the first appointment. For each member, for clinical outcomes we selected the first available weekly record ending on or after day 119; when no record reached this cutoff, the last available record was used. Clinical measures included DOCS severity, Q-LES-Q total, and WHODAS total scores. Baseline values were the baseline scores recorded in the source data, and follow-up values were the scores available in the selected final weekly record. Overall clinical change was calculated as follow-up minus baseline, with negative changes indicating improvement in DOCS and WHODAS and positive changes indicating improvement in Q-LES-Q. These measures described outcomes over variable observation periods and were not interpreted as outcomes at a uniform treatment endpoint.

Supplementary analyses evaluated outcomes at approximately 60 days to facilitate comparison with the earlier study ^15^. We selected the first available weekly record ending on or after day 60, or the last available record when follow-up ended earlier. (The 17-week and 60-day cutoffs defined the outcome assessment windows rather than treatment completion; members could continue treatment beyond these windows.) As an additional supplemental analysis, we assessed model classification performance in the implementation evaluation cohort. Observed and predicted adherence were defined using the same threshold of at least 12 sessions within 17 weeks. Accuracy, sensitivity, and precision were calculated overall and by interaction category among members with available predictor records.

For each group, we calculated means, standard errors, and 95% confidence intervals. Separate one-way analyses of variance evaluated unadjusted group differences in treatment attendance and each clinical outcome. Post hoc pairwise comparisons used Tukey adjustment for the supplementary tables. Outcome-specific analyses included members with nonmissing values for the relevant measure. Differences in observation duration, missing assessments, and retrospective engagement classification were considered when interpreting the findings.

## Results

### Model Performance and Bias

The model demonstrated moderate predictive performance in 5-fold cross-validation, explaining 37.6% of the variance in treatment attendance (R² = 0.376), with a mean absolute error of 4.58 sessions and minimal overall prediction bias. Classification accuracy was 74.3%, with 53.9% sensitivity and 64.2% precision for nonadherence (Table S2). Additional evaluation in the implementation evaluation cohort yielded 71.2% classification accuracy among 2,891 members, with 48.5% sensitivity and 67.9% precision for nonadherence (Table S6). After model selection, the contribution of each predictor to the final model’s predictions was quantified post hoc using SHAP (SHapley Additive exPlanations) values (Table S5). The most influential features were the cumulative number of the assigned therapist’s patients who had achieved the treatment goal, the interaction between the number of early-treatment visits and patient age group, the number of app opens, and the network-wide appointment sequence number at the patient’s final early-treatment session.

Overall, the model bias was low across subgroups; all subgroups showed mean errors (the average difference between predicted and observed values) of less than one visit, with the majority of errors less than a quarter of a visit.

#### Gender

Prediction error was similar by gender, with both female and male members showing a mean error of 0.06 visits.

#### Age

Larger differences were observed across age groups. Members younger than 18 had the highest positive mean error (M = 0.21 visits), whereas older age groups generally showed negative mean errors, including members aged 30–45 (M = -0.23), 45–60 (M = -0.26), and 60–80 (M = - 0.10). The smallest absolute mean error was observed among members aged 18–30 (M = 0.03). The 80+ group showed the largest negative mean error (M = -0.68), although this estimate should be interpreted with caution given the small subgroup size.

#### Geography

Prediction error also varied by geographic region. Mean errors were close to zero in the Northeast (M = 0.09) and Pacific regions (M = 0.07), but were more negative in the Midwest (M = -0.21), Southeast (M = -0.23), Canada (M = -0.69), and Other Country group (M = -0.75).

#### Medication status

Members taking medication had a near-zero mean error (M = 0.04), whereas those not taking medication showed a modest negative mean error (M = -0.19) (Table 2).

**Table 2.** Group-level bias in predicted treatment exposure by demographic, treatment-history, and baseline clinical characteristics in the training sample. Bias was calculated within each subgroup as the mean model-predicted number of visits by week 17 minus the mean observed number of visits by week 17. Positive values indicate overprediction and negative values indicate underprediction.

| Characteristic | Subgroup | Mean prediction error, visits | n |
|---|---|---|---|
| Gender | Female | 0.06 | 20,791 |
|  | Male | 0.06 | 11,592 |
| Age, years | <18 | 0.21 | 5,604 |
|  | 18–30 | 0.03 | 18,964 |
|  | 30–45 | −0.23 | 10,811 |
|  | 45–60 | −0.26 | 2,344 |
|  | 60–80 | −0.10 | 535 |
|  | >80 | −0.68 | 4 |
| Geographic region | Canada | −0.69 | 161 |
|  | Midwest | −0.21 | 5,245 |
|  | Northeast | 0.09 | 12,162 |
|  | Other country | −0.75 | 418 |
|  | Pacific | 0.07 | 11,611 |
|  | Southeast | −0.23 | 8,315 |
| Background medication use | Yes | 0.04 | 25,908 |
|  | No | −0.19 | 12,320 |
| Self-reported OCD duration, years | <5 | −0.10 | 4,481 |
|  | 5–10 | −0.06 | 2,207 |
|  | 10–15 | −0.11 | 1,301 |
|  | 15–20 | −0.18 | 1,121 |
|  | 20–25 | −0.18 | 455 |
|  | ≥25 | −0.41 | 650 |
| Baseline OCD severity | <10 | −0.50 | 2,962 |
|  | 10–20 | 0.00 | 9,416 |
|  | 20–30 | 0.08 | 10,481 |
|  | 30–40 | 0.05 | 7,644 |
|  | 40–50 | 0.07 | 3,977 |
|  | ≥50 | −0.13 | 2,259 |

#### Duration of illness

Across OCD duration groups, mean errors became more negative with longer reported OCD history, ranging from -0.10 among members with less than 5 years of OCD to -0.41 among those with 25 or more years.

#### Baseline OCD severity

By baseline OCD severity, the largest negative mean error was observed among members with DOCS scores below 10 (M = -0.50), while most moderate-to-severe groups had mean errors close to zero, including scores of 10–20 (M = 0.00), 20–30 (M = 0.08), 30–40 (M = 0.05), and 40–50 (M = 0.07) (Table 2).

### Peer Support Evaluation

#### Treatment Session Attendance

Cumulative treatment session attendance differed significantly across the four groups at approximately 17 weeks (119 days) after treatment initiation (P < 0.001; Tables 3 and 4; Figure 1). The Engaged group completed the greatest number of sessions (M = 16.7, SE = 0.4, 95% CI [15.8, 17.6]), followed by the Contacted but Not Engaged group (M = 15.2, SE = 0.2, 95% CI [14.7, 15.6]), the Not at Risk group (M = 10.8, SE = 0.2, 95% CI [10.2, 11.4]), and the Not Contacted group (M = 7.7, SE = 0.4, 95% CI [6.6, 8.7]). All four groups differed significantly from one another.

**Figure 1.**
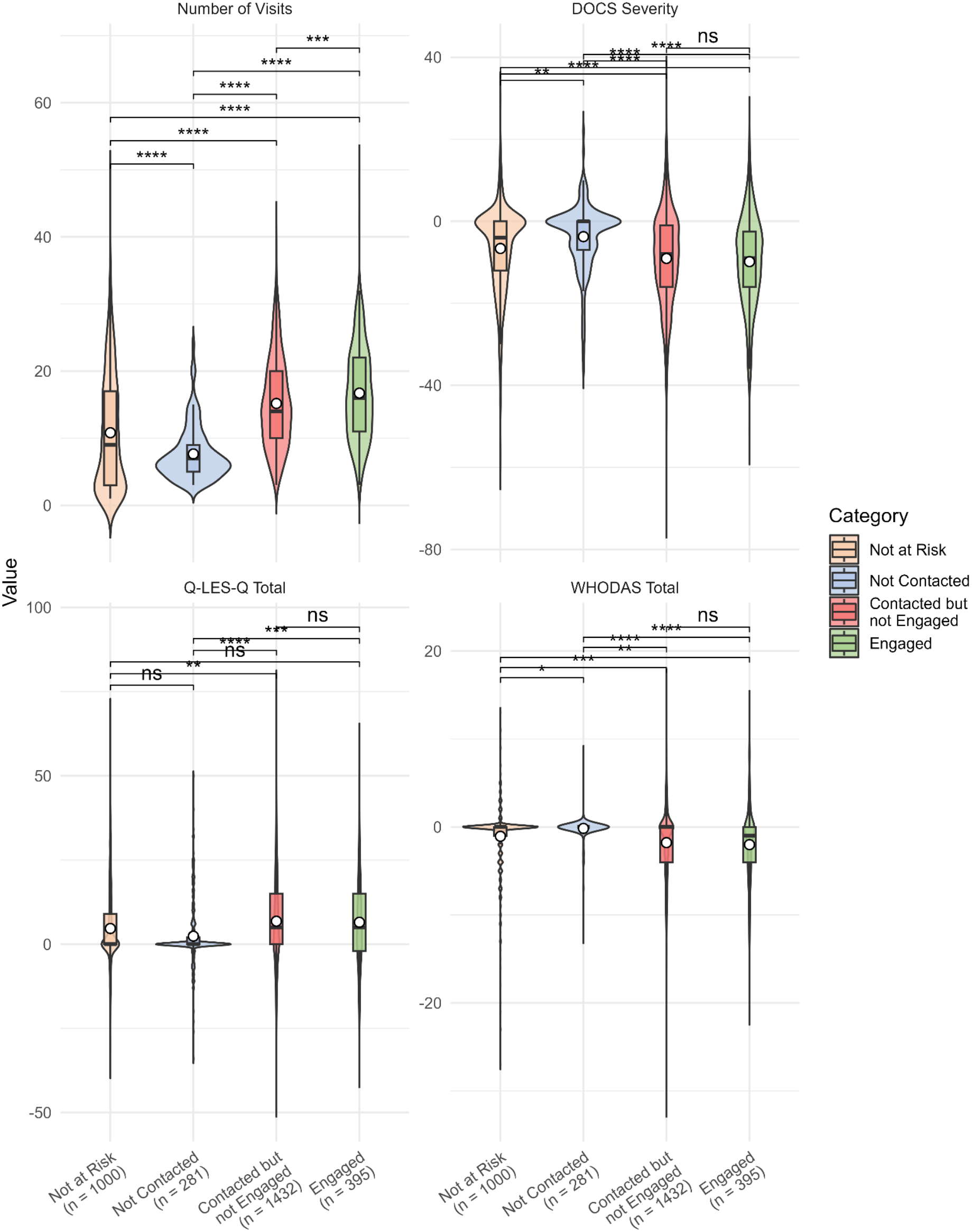
Overall-change clinical measures by interaction category during the first 17 weeks (119 days) of treatment. Violin plots show the distribution of cumulative number of visits and overall change in DOCS severity, Q-LES-Q total, and WHODAS total across interaction categories during approximately the first 17 weeks of treatment. Embedded boxplots show the interquartile range, with the middle line indicating the median; dots indicate group means. Interaction categories were defined retrospectively based on model-predicted risk and peer-support messaging status: Not at Risk, patients not identified as high risk by the prediction model; Not Contacted, high-risk patients who were not contacted because of Member Advocate capacity limits; Contacted but Not Engaged, high-risk patients who were contacted but did not reply or engage; and Engaged, high-risk patients who were contacted and engaged in follow-up messaging. Brackets and asterisks indicate Tukey-adjusted post hoc pairwise comparisons between interaction categories within each outcome panel. Asterisks denote adjusted *P*-values: *P* < 0.05 (*)*, P <* 0.01 (**), *P <* 0.001 (***), and *P* < 0.0001 (****); ns indicates a nonsignificant comparison.

**Table 3.** Visits and clinical measures by interaction category during the first 17 weeks (119 days) of treatment. Values are means with SE and 95% confidence intervals for cumulative visits and overall change in clinical measures across four interaction categories. Interaction categories were defined retrospectively based on model-predicted risk and peer-support messaging status: Not at Risk, patients not identified as high risk by the prediction model; Not Contacted, high-risk patients who were not contacted because of Member Advocate capacity limits; Contacted but Not Engaged, high-risk patients who were contacted but did not reply or engage; and Engaged, high-risk patients who were contacted and engaged in follow-up messaging. Statistical significance groups are based on post hoc pairwise comparisons; categories sharing at least one letter are not significantly different (see Table 4 for ANOVA results).

| Variable | Measure type | Mean | SE | Lower 95% CI | Upper 95% CI | Sig. group | Mean | SE | Lower 95% CI | Upper 95% CI | Sig. group | Mean | SE | Lower 95% CI | Upper 95% CI | Sig. group | Mean | SE | Lower 95% CI | Upper 95% CI | Sig. group |
|---|---|---|---|---|---|---|---|---|---|---|---|---|---|---|---|---|---|---|---|---|---|
|  |  | Not at Risk |  |  |  |  | Not Contacted |  |  |  |  | Contacted but Not Engaged |  |  |  |  | Engaged |  |  |  |  |
| Number of visits | 17-Week Visit | 10.8 | 0.2 | 10.2 | 11.4 | b | 7.7 | 0.4 | 6.6 | 8.7 | a | 15.2 | 0.2 | 14.7 | 15.6 | c | 16.7 | 0.4 | 15.8 | 17.6 | d |
| DOCS Severity | Overall Change (17 Weeks) | -6.6 | 0.4 | -7.6 | -5.7 | b | -3.8 | 0.7 | -5.5 | -2.1 | c | -9.1 | 0.3 | -9.8 | -8.3 | a | -9.8 | 0.5 | -11.2 | -8.5 | a |
| Q-LES-Q Total | Overall Change (17 Weeks) | 4.6 | 0.5 | 3.4 | 5.8 | ab | 2.4 | 0.8 | 0.3 | 4.4 | a | 6.8 | 0.4 | 5.9 | 7.7 | c | 6.5 | 0.7 | 4.8 | 8.2 | bc |
| WHODAS Total | Overall Change (17 Weeks) | -1.1 | 0.2 | -1.4 | -0.7 | b | -0.2 | 0.3 | -0.8 | 0.5 | c | -1.8 | 0.1 | -2.1 | -1.5 | a | -2.0 | 0.2 | -2.5 | -1.5 | a |

**Table 4.** Test results by analysis of variance (ANOVA) for visits and clinical measures by interaction category during the first 17 weeks (119 days) of treatment. P-values represent the overall effect of interaction category on cumulative visits and overall changes in clinical measures during approximately the first 17 weeks of treatment (the first available weekly observation ending on or after day 119 was used; when follow-up ended before day 119, the last available observation was used). Significance levels are indicated as follows: P < 0.05 (*), P < 0.01 (**), and P < 0.001 (***).

| Variable | Measure type | df | ANOVA F-value for interaction groups | ANOVA P-value for interaction groups | Sig. |
|---|---|---|---|---|---|
| Number of visits | 17-Week Total | 3013 | 159.3 | <0.001 | *** |
| DOCS Severity | Overall Change | 2727 | 25.4 | <0.001 | *** |
| Q-LES-Q Total | Overall Change | 2592 | 10.6 | <0.001 | *** |
| WHODAS Total | Overall Change | 2596 | 15.5 | <0.001 | *** |

#### Clinical Outcomes Analysis

DOCS severity change differed significantly across groups (P < 0.001). Mean changes were -9.8 points in the Engaged group (SE = 0.5, 95% CI [-11.2, -8.5]), -9.1 points in the Contacted but Not Engaged group (SE = 0.3, 95% CI [-9.8, -8.3]), -6.6 points in the Not at Risk group (SE = 0.4, 95% CI [-7.6, -5.7]), and -3.8 points in the Not Contacted group (SE = 0.7, 95% CI [-5.5, -2.1]). Both contacted groups showed greater reductions than either uncontacted group, with no significant difference between the two contacted groups. The Not at Risk group also showed a greater reduction than the Not Contacted group. Q-LES-Q Total improvement differed significantly across groups (P < 0.001). Mean increases were 6.8 points in the Contacted but Not Engaged group (SE = 0.4, 95% CI [5.9, 7.7]), 6.5 points in the Engaged group (SE = 0.7, 95% CI [4.8, 8.2]), 4.6 points in the Not at Risk group (SE = 0.5, 95% CI [3.4, 5.8]), and 2.4 points in the Not Contacted group (SE = 0.8, 95% CI [0.3, 4.4]). Both contacted groups showed greater improvement than the Not Contacted group. The Contacted but Not Engaged group also showed greater improvement than the Not at Risk group; the remaining pairwise differences were not significant. WHODAS Total change differed significantly across groups (P < 0.001). Mean changes were -2.0 points in the Engaged group (SE = 0.2, 95% CI [-2.5, -1.5]), -1.8 points in the Contacted but Not Engaged group (SE = 0.1, 95% CI [-2.1, -1.5]), -1.1 points in the Not at Risk group (SE = 0.2, 95% CI [-1.4, -0.7]), and -0.2 points in the Not Contacted group (SE = 0.3, 95% CI [-0.8, 0.5]). Both contacted groups showed greater reductions than either uncontacted group, with no significant difference between the two contacted groups. The Not at Risk group also showed a greater reduction than the Not Contacted group.

#### Sensitivity analysis – exclusion of those with <3 week treatment duration

As a sensitivity analysis, we repeated the 17-week comparisons after excluding members whose treatment duration was less than three weeks, since early discontinuation may include members referred to care outside the program and therefore may not always reflect true nonadherence to the recommended treatment. In this restricted sample, both contacted groups continued to complete more sessions and show greater clinical improvement than the Not Contacted group. However, the magnitude of the difference in number of sessions between the Not at Risk group and the contacted groups narrowed (Supplementary Figure S3). Further, clinical outcome differences between the contacted groups and the Not at Risk group were no longer statistically significant.

#### Comparison with the previous model (first 60 days)

To provide a follow-up window comparable to that of the previous evaluation ^15^, treatment attendance and clinical outcomes were also examined over approximately the first 60 days of treatment (Tables S3 and S4; Supplementary Figure 1). Cumulative session attendance differed significantly across the four groups (P < 0.001). The Engaged group completed the most sessions (M = 10.3, SE = 0.2, 95% CI [9.8, 10.8]), followed by the Contacted but Not Engaged group (M = 9.6, SE = 0.1, 95% CI [9.3, 9.8]), the Not at Risk group (M = 8.2, SE = 0.1, 95% CI [7.9, 8.5]), and the Not Contacted group (M = 7.0, SE = 0.3, 95% CI [6.3, 7.6]); all four groups differed significantly from one another. Based on the observed average session duration of approximately 55.2 minutes, these values correspond to approximately 9.5, 8.8, 7.5, and 6.4 hours of therapy, respectively. Engaged patients therefore received approximately 0.6 more therapy hours (7.3% more treatment) than Contacted but Not Engaged patients and approximately 3.0 more therapy hours (47.1% more) than Not Contacted patients, whereas Contacted but Not Engaged patients received approximately 2.4 more therapy hours (37.1% more) than Not Contacted patients.

DOCS severity change differed significantly across groups (P = 0.004). Both contacted groups showed greater reductions (Engaged: -5.8, SE = 0.5, 95% CI [-7.1, -4.6]; Contacted but Not Engaged: -5.5, SE = 0.3, 95% CI [-6.2, -4.9]) than the Not Contacted group (-3.4, SE = 0.6, 95% CI [-4.9, -1.8]), with no significant difference between the two contacted groups; the Not at Risk group (-4.8, SE = 0.3, 95% CI [-5.6, -4.0]) did not differ significantly from any other group. Q-LES-Q Total improvement also differed significantly across groups (P < 0.001). Both contacted groups (Engaged: 5.2, SE = 0.6, 95% CI [3.7, 6.7]; Contacted but Not Engaged: 5.1, SE = 0.3, 95% CI [4.3, 6.0]) improved more than the Not Contacted group (2.0, SE = 0.7, 95% CI [0.1, 3.8]), and the Not at Risk group (3.9, SE = 0.4, 95% CI [2.9, 5.0]) did not differ significantly from any other group. WHODAS Total change did not differ across groups over the first 60 days (P = 0.763), with mean changes close to zero in all groups.

## Discussion

### Peer Support to Promote Treatment Adherence

Over the first 17 weeks of treatment, a critical treatment window, cumulative ERP attendance differed across interaction groups. At-risk members who engaged with outreach completed the most sessions, followed by at-risk members who were contacted but did not engage, those identified as not at risk, and at-risk members who were not contacted. Both contacted groups had approximately twice the number of sessions in the first 17 weeks as those not contacted. Further, both contacted groups showed more than twice the improvement in OCD severity, functional disability, and quality of life as at-risk members who were not contacted. These findings suggest that targeted outreach to those at-risk of nonadherence is associated with greater treatment participation and clinical improvement, although the observational design precludes causal interpretation.

Quality-of-life improvement was greater in both contacted groups than in the Not Contacted group. The Contacted but Not Engaged group also improved more than the Not at Risk group, whereas the difference between Engaged and Not at Risk members was not statistically significant. In addition, both contacted groups showed greater reductions in functional disability than either uncontacted group. These associations suggest that the observed differences extend beyond OCD symptoms to quality of life and daily functioning.

Although Engaged members completed more sessions than members who were contacted but did not engage, differences in DOCS, Q-LES-Q, and WHODAS changes between these groups were not statistically significant. Greater attendance in the Engaged group therefore did not necessarily translate to additional improvement in these clinical measures during the first 17 weeks. However, the absence of a statistically significant difference does not establish that clinical outcomes were equivalent between these groups.

### Comparison With the Previous Model-Guided Outreach Evaluation

The present findings extend an earlier evaluation of model-guided peer-support outreach conducted within the same digital ERP program. In the previous study ^15^, high-risk patients who engaged with a Member Advocate completed 7.3 hours of therapy within the first 60 days, compared with 5.6 hours among those who were contacted but did not engage, representing 1.7 additional therapy hours (30.4% more treatment). High-risk patients who were not contacted also completed 5.6 hours of therapy, such that engaged patients received 30.4% more treatment than this group as well. Engagement was also associated with an additional 2.41-point reduction in DOCS scores ^15^. In the current cohort, over a comparable 60-day window, the greatest amount of treatment was again observed among patients who engaged with outreach (approximately 9.5 vs. 8.8 therapy hours among those contacted but not engaged). However, the additional treatment associated with engagement was considerably smaller than in the previous study (approximately 7% vs. 30.4% more therapy hours), and the 17-week analysis showed a similarly modest difference (approximately 10% more sessions). Consistent with this, differences in clinical outcomes between the two contacted groups were not statistically significant at either time point.

A notable difference between the two evaluations concerned patients who received outreach but did not subsequently engage. In the earlier study, contacted but non-engaged high-risk patients and high-risk patients who were not contacted each completed approximately 5.6 therapy hours, and contact alone was not significantly associated with DOCS improvement ^15^. In contrast, over the same 60-day window in the current cohort, Contacted but Not Engaged patients completed approximately 37% more therapy hours than Not Contacted patients (8.8 vs. 6.4 hours), and Engaged patients approximately 47% more (9.5 hours). Both contacted groups also showed greater improvement in OCD severity and quality of life than the Not Contacted group at 60 days, and the attendance and clinical differences were larger at 17 weeks. Because cohort composition, prediction models, and outcome assessment differed between the two studies, these between-study comparisons should be interpreted cautiously.

### Potential Benefits of Outreach Even Without Subsequent Patient Engagement

The current analysis revealed an unexpected outcome that patients predicted by the algorithm to be at elevated risk of nonadherence who were contacted but did not subsequently engage in messaging with peer support completed more treatment sessions than predicted high-risk patients who were not contacted. This finding raises the possibility that outreach may influence participation without observable bidirectional interaction, but differences in patient selection and outreach timing provide alternative explanations. Previous OCD research has shown that proactive, scheduled clinician contact can improve completion of computer-assisted ERP compared with support available only upon patient request ^16^. Brief reminders and therapist check-ins are also commonly incorporated into effective internet-delivered CBT programs to prompt continued participation when patients become inactive ^17^. However, these interventions were from clinicians and were more specific to treatment elements than non-specific messaging from peer support. Further, additional weekly coaching did not improve treatment use beyond minimally supported computerized CBT in one trial ^18^.

Our earlier evaluation of the NOCD peer-support intervention found similar therapy hours among predicted high-risk, contacted patients who did not engage and predicted high-risk patients who were not contacted ^15^. One possible explanation is that the updated regression model allowed patients to be ranked by predicted session counts, potentially supporting more granular outreach prioritization than a binary classification. However, the observed between-study differences do not establish improved targeting or identify which members benefited from outreach. Differences in cohort composition, operational procedures, and outcome measurement may also contribute. Direct comparisons of the models on the same patients, together with prospective evaluation of outreach allocation, would have been needed to test these explanations. The observed attendance pattern is compatible with the hypothesis that initial outreach can act as a supportive cue, even when members do not reply. A message could remind members of treatment goals, signal that assistance is available, or prompt scheduling. However, message receipt, reading, and psychological engagement were not measured, so these mechanisms remain speculative. Randomized or appropriately designed prospective evaluations are needed to determine whether low-burden outreach improves attendance.

Another somewhat unexpected finding was the relatively low mean number of cumulative sessions (10.8) in the Not at Risk group. However, the sensitivity analysis of those who had at least three weeks of treatment showed that the Not at Risk group’s number of cumulative sessions was closer to the number of those in the contacted groups, and there were no longer any significantly different clinical outcomes. This suggests that some who may have appeared to be false negatives (flagged by the model as Not at Risk but who had a low number of sessions) might have been referred out early, e.g. to a higher level of care or for treatment of an interfering comorbid condition, and thus not truly nonadherent.

#### Interpretation and Clinical Relevance of Adherence Predictors

The relative importance of individual features in the prediction model should be interpreted cautiously. SHAP values quantify a feature’s contribution to predictions within the fitted multivariate model rather than its independent or causal effect on treatment adherence. Because the model can capture nonlinear relationships and interactions among features, the predictive contribution of a given variable may depend on the values of other patient-, therapist-, and treatment-related characteristics and therefore should not be interpreted in isolation. Accordingly, highly ranked features are best understood as signals that contribute to individualized risk estimation rather than as discrete determinants of adherence.

Notwithstanding, combinations of baseline characteristics have potential utility because they could provide information about adherence risk before disengagement becomes observable, allowing supportive interventions to be initiated early in care ^19–21^. Previous studies have associated characteristics such as symptom severity, avoidance, treatment expectancy or readiness, comorbidity, and demographic factors with treatment adherence or outcomes, although findings have varied considerably across studies ^19–29^. However, much of this literature has relied on regression-based analyses designed to estimate associations at the group level, which do not necessarily translate into accurate predictions for individual patients. Studies applying machine-learning approaches to clinical predictors have provided greater flexibility for modeling complex relationships, but OCD studies have generally been based on samples ranging from tens to several hundred patients, raising concerns about the stability and generalizability of predictive estimates ^30–33^. The present model did not rely predominantly on traditional baseline clinical characteristics; instead, its most influential features included a mixture of baseline characteristics, early-treatment behaviors, and therapist- and system-level measures (Table S5).

Early-treatment behavioral features may be particularly informative because they capture emerging patterns of participation after ERP has begun. Several of the most influential patient-level features reflected engagement with treatment or the digital platform, including app use, completion of session ratings and assessments, consecutive completed appointments, number of completed visits, time since the previous session, and canceled appointments (Table S5). Behavioral avoidance is especially relevant in ERP because engaging with feared stimuli rather than avoiding them is central to treatment, and greater avoidance has previously been associated with poorer treatment outcomes ^23,34^. In routine care, avoidance or emerging ambivalence about treatment may partly manifest through behaviors such as postponing or canceling appointments, interruptions in consecutive attendance, or difficulty maintaining a regular treatment cadence. These behaviors are not specific to avoidance, however, and may also reflect logistical, financial, scheduling, access, or other barriers. Their predictive value may therefore arise from capturing multiple pathways through which continued participation in ERP becomes more difficult. The prominence of therapist- and system-level features further suggests that adherence risk reflects not only characteristics of the patient but also the context in which treatment is delivered.

The distinction between predictive and modifiable features is important when considering how these risk estimates might inform intervention. Some emerging behavioral signals may reflect barriers that can potentially be addressed through outreach. For example, an MA may be able to help a patient troubleshoot scheduling or logistic difficulties, encourage continued engagement when avoidance or ambivalence is interfering with attendance, or connect the patient with available support resources. Other predictive characteristics, such as age, insurance status, prior patient characteristics, or features of the therapist and treatment system, are not themselves readily modifiable through peer support. Their value may instead lie in identifying patients who could benefit from additional support that helps compensate for or circumvent the risk associated with those circumstances. Thus, the prediction model does not need to identify a directly modifiable cause of nonadherence to be clinically useful. By combining information available at treatment entry with rapidly emerging behavioral and care-delivery signals, it can identify patients who may benefit from timely outreach, while messaging and subsequent MA engagement provide an opportunity to address potentially modifiable barriers to remaining in ERP.

### Subgroup Bias and Model Generalizability

The subgroup analysis indicated a small degree of systematic directional bias in the model. Mean prediction errors were close to zero across gender, medication status, and most age and baseline-severity groups, and most subgroup-level errors were less than one-quarter of a visit. Greater underprediction was observed among members from Canada and other countries (Table 2). These findings may reflect reduced model transportability outside the United States, as the training data were composed predominantly of U.S. members and the non-U.S. subgroups were comparatively small. Differences in health care access, insurance coverage, and social and cultural factors across countries may also not have been adequately represented by the available predictors. Thus, the model should be further evaluated and, if necessary, recalibrated before broader application in non-U.S. populations.

Prediction errors also became progressively more negative with longer OCD illness duration, suggesting that the model modestly underestimated treatment exposure among members with more chronic OCD (Table 2). This pattern may indicate that the length of time a patient has lived with OCD captures aspects of treatment history, clinical complexity, prior treatment experience, or motivation that were not fully represented by the included variables. However, the magnitude of this underprediction was small, and the longer-duration subgroups contained fewer members; therefore, this finding should be interpreted as a potential area for additional evaluation rather than evidence of substantial model bias. Similarly, the comparatively large error among members aged 80 years or older was based on only four individuals and should not be interpreted as a reliable subgroup effect. Over time, as the number of those outside of the U.S. and those older than 80 years who are treated grows, reanalysis is warranted. In addition, because the present analysis focused on mean prediction error, future evaluations should also compare subgroup-specific absolute error, calibration, and uncertainty to determine whether model accuracy, rather than only the direction of error, differs across patient groups.

### Limitations

The retrospective observational design limits causal interpretation of the associations between outreach, messaging engagement, treatment attendance, and clinical change. Members who engaged may have differed in motivation, readiness, or other unmeasured characteristics, and capacity-limited outreach was not randomly assigned. Although the approximately 17-week window improved comparability of follow-up, group membership depended on outreach and engagement after treatment initiation, and some sessions occurred before outreach. The first clinical assessment ending on or after day 119 provided an approximate endpoint for some; members without such an assessment contributed their last available observation. Differences in record availability and clinical assessment timing may therefore affect comparisons. Future studies should account explicitly for outreach timing and distinguish the overall association of outreach with clinical outcomes from pathways operating through treatment attendance. Such work should also examine the timing, frequency, and content of peer-support interactions.

The prediction model itself also had limitations. In five-fold cross-validation, the final model explained 37.6% of the variance in treatment attendance, with a mean absolute error of 4.58 sessions. When predictions were classified using the prespecified adherence threshold, accuracy was 74.3%, with 53.9% sensitivity and 64.2% precision for nonadherence, while mean signed error was close to zero, indicating little overall directional bias in predicted session counts (Table S2). Thus, although the model captured meaningful variation in adherence, it missed almost half of all patients who ultimately became non-adherent and also classified some patients as non-adherent who subsequently met the adherence criterion. The former means that some patients who ultimately became non-adherent would not have been prioritized for outreach, whereas false-positive identification could direct limited outreach resources toward patients who may not have required additional support. Accordingly, the model should be viewed as a tool for prioritizing outreach under resource constraints rather than as an exhaustive or definitive classification of future adherence.

Finally, because adherence was defined using a specific session-completion threshold and the analysis was conducted within a digital ERP program for OCD, the findings may not generalize to other definitions of adherence, treatment settings, or patient populations.

## Conclusion

Overall, these findings support the potential benefits of adherence-focused interventions in digital ERP care. Patients predicted to be at risk who were contacted completed approximately twice as many ERP treatment sessions over the first 17 weeks and showed more than twice the improvement in OCD symptoms, quality of life, and functional disability as at-risk patients who were not contacted. These results suggest that proactive strategies to identify patients at risk for dropout in order to support their continued participation may be important for maximizing the real-world effectiveness of ERP.

## Data Availability

The datasets analyzed in this study contain confidential patient information and are proprietary to NOCD, Inc. Due to patient privacy and confidentiality restrictions, the datasets are not publicly available. Requests for data access may be directed to the corresponding author and are subject to institutional approval and appropriate data use agreements.

---

**Supplementary Figure S1.**
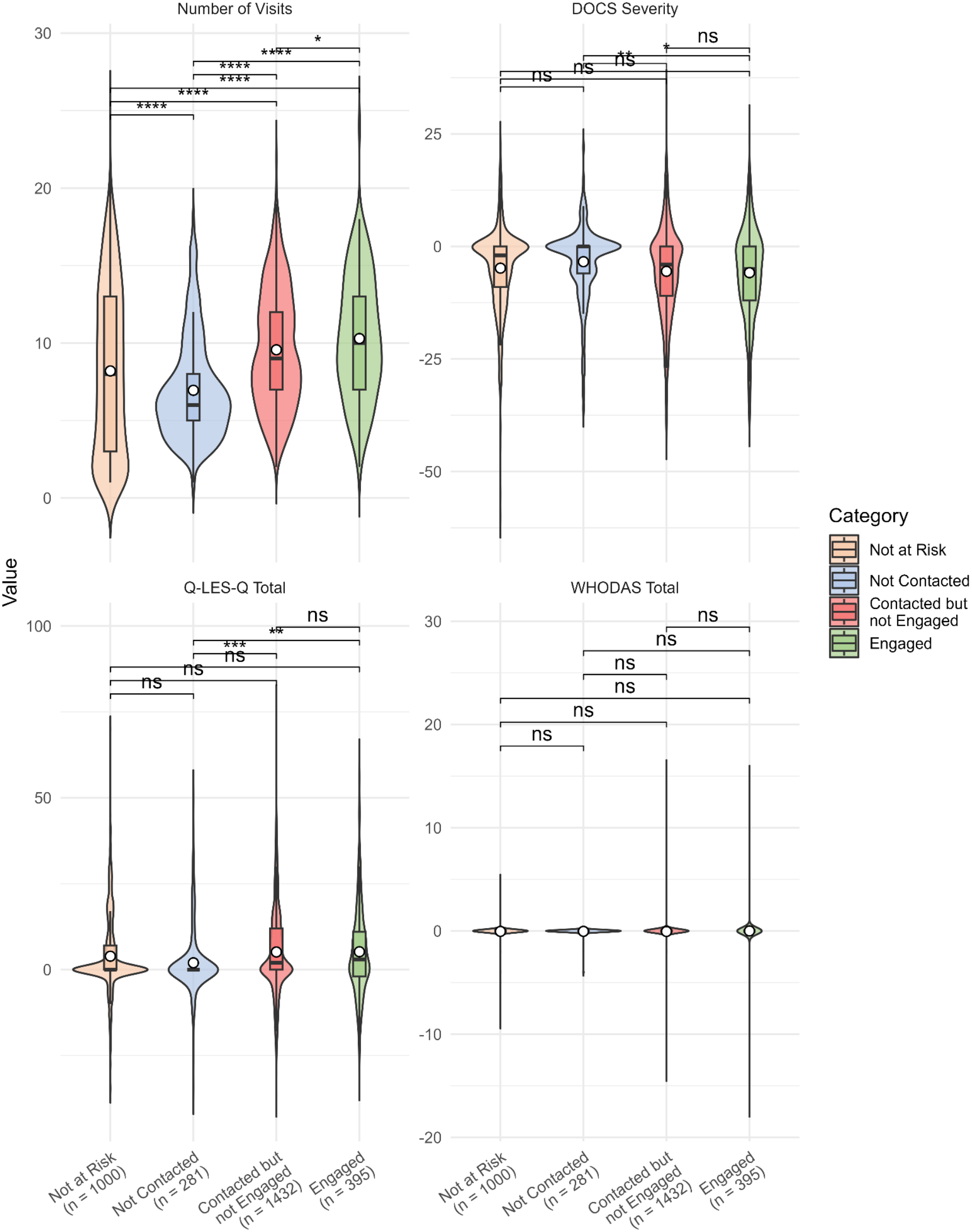
Overall-change clinical measures by interaction category during the first 60 days of treatment. Violin plots show the distribution of cumulative number of visits and overall change in DOCS severity, Q-LES-Q total, and WHODAS total across interaction categories during approximately the first 60 days of treatment. For each patient, the first available weekly observation ending on or after day 60 was used; when follow-up ended before day 60, the last available observation was used. Embedded boxplots show the interquartile range, with the middle line indicating the median; dots indicate group means. Interaction categories were defined retrospectively based on model-predicted risk and peer-support messaging status: Not at Risk, patients not identified as high risk by the prediction model; Not Contacted, high-risk patients who were not contacted because of Member Advocate capacity limits; Contacted but Not Engaged, high-risk patients who were contacted but did not reply or engage; and Engaged, high-risk patients who were contacted and engaged in follow-up messaging. Brackets and asterisks indicate Tukey-adjusted post hoc pairwise comparisons between interaction categories within each outcome panel. Asterisks denote adjusted *P*-values: *P* < 0.05 (*), *P* < 0.01 (**), *P* < 0.001 (***), and *P* < 0.0001 (****); ns indicates a nonsignificant comparison.

**Supplementary Figure S2.**
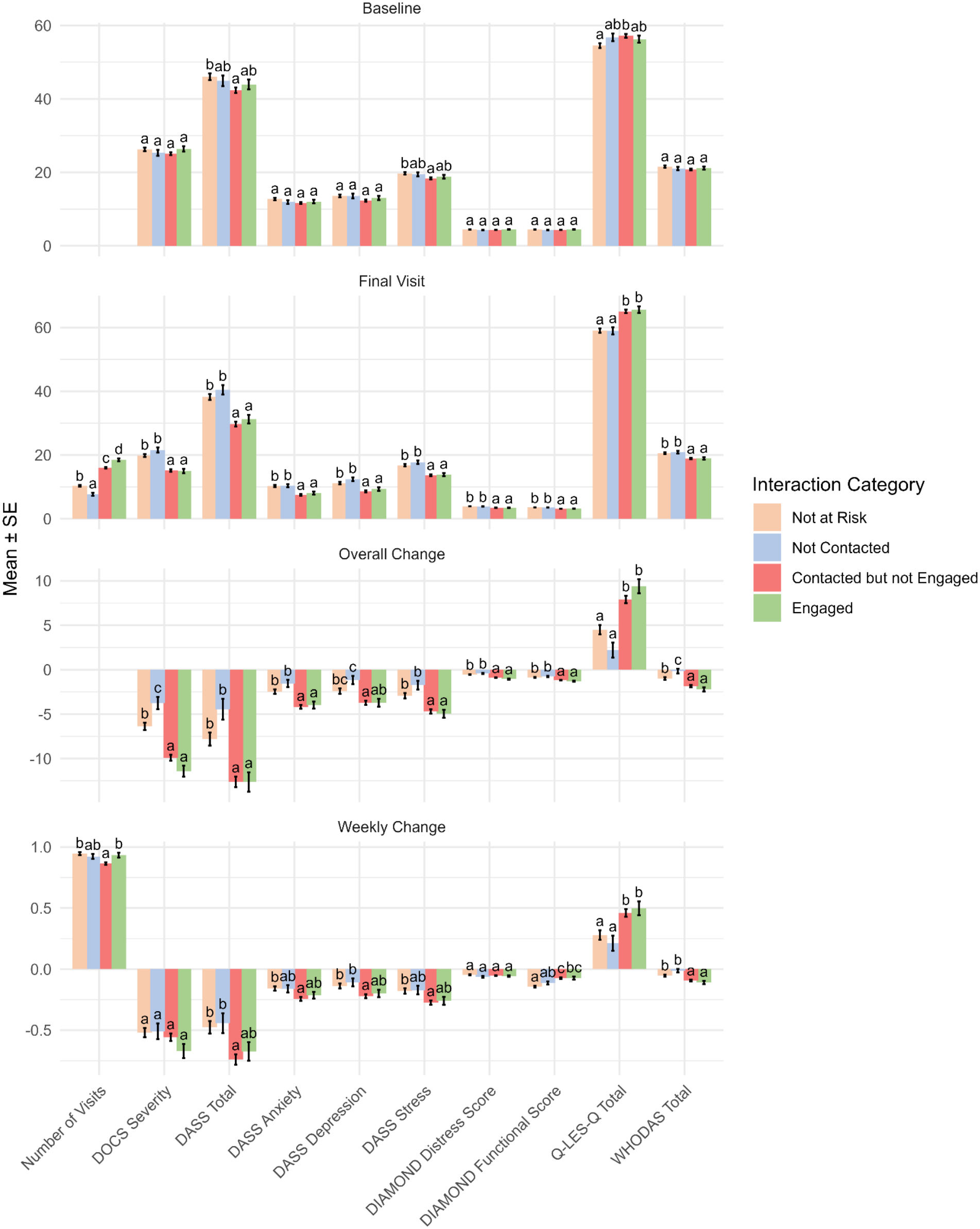
Treatment attendance and clinical measures over the full available follow-up period by interaction category. Bars show estimated marginal means ± SE for each interaction category. Interaction categories were defined retrospectively based on model-predicted risk and peer-support messaging status: Not at Risk: patients not identified as high risk by the prediction model; Not Contacted: high-risk patients who were not contacted because of Member Advocate capacity limits; Contacted but Not Engaged: high-risk patients who were contacted but did not reply or engage; and Engaged: high-risk patients who were contacted and engaged in follow-up messaging. Letters above bars indicate significant groups from post hoc pairwise comparisons; categories sharing at least one letter are not significantly different, at *P*<0.05. Clinical measures include the number of visits, DOCS severity, DASS total and subscale scores, DIAMOND distress and functional scores, Q-LES-Q total, and WHODAS total.

**Supplementary Figure S3.**
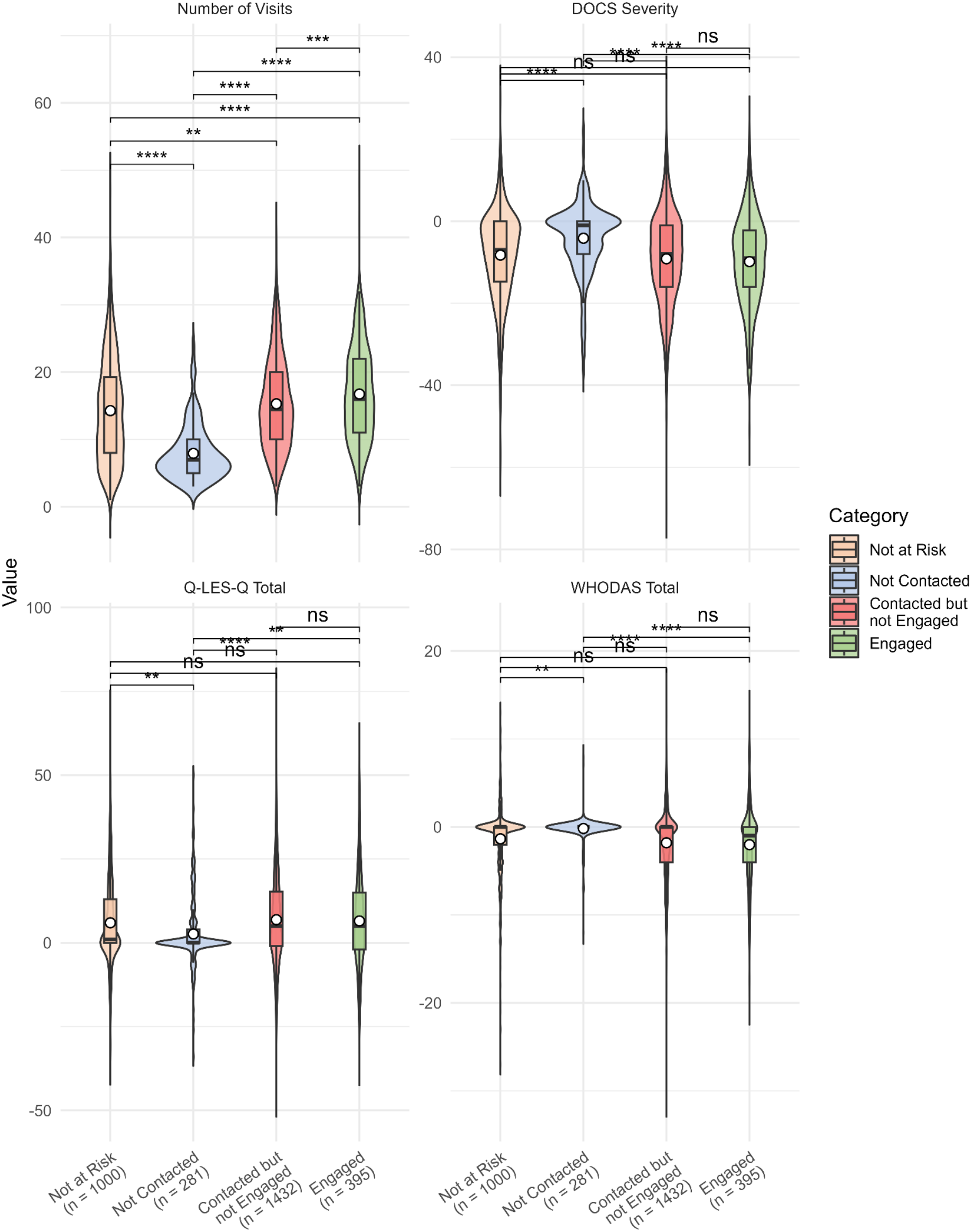
Cumulative treatment attendance and overall changes in clinical measures by interaction category during approximately the first 17 weeks (119 days) of treatment, excluding members with less than three weeks of treatment. Violin plots show the distributions of cumulative number of visits and overall changes in DOCS severity, Q-LES-Q total, and WHODAS total across interaction categories. For each patient, the first available weekly observation ending on or after day 119 was used; when follow-up ended before day 119, the last available observation was used. Embedded boxplots show the interquartile range, with the middle line indicating the median; dots indicate group means. Interaction categories were defined retrospectively based on model-predicted risk and peer-support messaging status: Not at Risk, patients not identified as high risk by the prediction model; Not Contacted, high-risk patients who were not contacted because of Member Advocate capacity limits; Contacted but Not Engaged, high-risk patients who were contacted but did not reply or engage; and Engaged, high-risk patients who were contacted and engaged in follow-up messaging. Brackets and asterisks indicate Tukey-adjusted post hoc pairwise comparisons between interaction categories within each outcome panel. Asterisks denote adjusted *P*-values: *P* < 0.05 (*), *P* < 0.01 (**), *P* < 0.001 (***), and *P* < 0.0001 (****); ns indicates a nonsignificant comparison.

**Supplementary Table S1.** Cross-validated performance of candidate models for predicting ERP treatment adherence.

| Model | Model type | Accuracy | Precision | Recall |
|---|---|---|---|---|
| CatBoost regressor | Regression | 0.75 | 0.78 | 0.77 |
| Gradient boosting regressor | Regression | 0.72 | 0.76 | 0.77 |
| Random forest regressor | Regression | 0.71 | 0.75 | 0.78 |
| Random forest classifier | Classification | 0.71 | 0.74 | 0.79 |
| Logistic regression | Classification | 0.68 | 0.71 | 0.79 |
| Ridge regression | Regression | 0.68 | 0.71 | 0.79 |
| Elastic net regression | Regression | 0.66 | 0.70 | 0.74 |
| Support vector machine classifier | Classification | 0.60 | 0.60 | 1.00 |
| *k*-nearest neighbors classifier | Classification | 0.60 | 0.66 | 0.68 |
| *k*-nearest neighbors regressor | Regression | 0.60 | 0.66 | 0.66 |
| Support vector machine regressor | Regression | 0.60 | 0.63 | 0.95 |

**Supplementary Table S2.** Five-fold cross-validation performance of the final treatment adherence prediction model (CatBoost regressor)

| Measure | 5-fold validation value | 95% CI lower | 95% CI upper |
|---|---|---|---|
| Mean absolute error, sessions | 4.58 | 4.52 | 4.64 |
| Root mean squared error, sessions | 5.75 | 5.68 | 5.82 |
| R<sup>2</sup> | 0.376 | 0.363 | 0.389 |
| Mean signed error, sessions | 0.005 | -0.051 | 0.057 |
| Accuracy, % | 74.3 | 73.7 | 75.0 |
| Nonadherence sensitivity, % | 53.9 | 51.9 | 55.8 |
| Nonadherence precision, % | 64.2 | 62.9 | 65.5 |

**Supplementary Table S3.** Visits and clinical measures by interaction category during the first 60 days of treatment. Values are means with SE and 95% confidence intervals for cumulative visits and changes in clinical measures during approximately the first 60 days of treatment (the first available weekly observation ending on or after day 60 was used; when follow-up ended before day 60, the last available observation was used) across four interaction categories. Weekly change was defined as overall change divided by the number of weeks observed through the selected time point. Interaction categories were defined retrospectively based on model-predicted risk and peer-support messaging status: Not at Risk, patients not identified as high risk by the prediction model; Not Contacted, high-risk patients who were not contacted because of Member Advocate capacity limits; Contacted but Not Engaged, high-risk patients who were contacted but did not reply or engage; and Engaged, high-risk patients who were contacted and engaged in follow-up messaging. Statistical significance groups are based on post hoc pairwise comparisons; categories sharing at least one letter are not significantly different.

| Variable | Measure type | Mean | SE | Lower 95% CI | Upper 95% CI | Sig. group | Mean | SE | Lower 95% CI | Upper 95% CI | Sig. group | Mean | SE | Lower 95% CI | Upper 95% CI | Sig. group | Mean | SE | Lower 95% CI | Upper 95% CI | Sig. group |
|  |  | Not at Risk |  |  |  |  | Not Contacted |  |  |  |  | Contacted but Not Engaged |  |  |  |  | Engaged |  |  |  |  |
|---|---|---|---|---|---|---|---|---|---|---|---|---|---|---|---|---|---|---|---|---|---|
| Number of visits | 60-Day Visit | 8.2 | 0.1 | 7.9 | 8.5 | b | 7.0 | 0.3 | 6.3 | 7.6 | a | 9.6 | 0.1 | 9.3 | 9.8 | c | 10.3 | 0.2 | 9.8 | 10.8 | d |
|  | Weekly Change | 1.0 | 0.0 | 0.9 | 1.0 | b | 0.8 | 0.0 | 0.7 | 0.9 | a | 1.1 | 0.0 | 1.1 | 1.1 | c | 1.2 | 0.0 | 1.1 | 1.3 | d |
| DOCS Severity | Overall Change (60 Day) | -4.8 | 0.3 | -5.6 | -4.0 | ab | -3.4 | 0.6 | -4.9 | -1.8 | b | -5.5 | 0.3 | -6.2 | -4.9 | a | -5.8 | 0.5 | -7.1 | -4.6 | a |
|  | Weekly Change | -0.6 | 0.0 | -0.7 | -0.5 | ab | -0.4 | 0.1 | -0.6 | -0.2 | b | -0.6 | 0.0 | -0.7 | -0.6 | a | -0.7 | 0.1 | -0.8 | -0.5 | a |
| Q-LES-Q Total | Overall Change (60 Day) | 3.9 | 0.4 | 2.9 | 5.0 | ab | 2.0 | 0.7 | 0.1 | 3.8 | a | 5.1 | 0.3 | 4.3 | 6.0 | b | 5.2 | 0.6 | 3.7 | 6.7 | b |
|  | Weekly Change | 0.5 | 0.0 | 0.3 | 0.6 | ab | 0.2 | 0.1 | 0.0 | 0.4 | a | 0.6 | 0.0 | 0.5 | 0.7 | b | 0.6 | 0.1 | 0.4 | 0.8 | b |
| WHODAS Total | Overall Change (60 Day) | 0.0 | 0.0 | -0.1 | 0.0 | a | 0.0 | 0.1 | -0.2 | 0.1 | a | -0.1 | 0.0 | -0.1 | 0.0 | a | 0.0 | 0.0 | -0.1 | 0.1 | a |
|  | Weekly Change | 0.0 | 0.0 | 0.0 | 0.0 | a | 0.0 | 0.0 | 0.0 | 0.0 | a | 0.0 | 0.0 | 0.0 | 0.0 | a | 0.0 | 0.0 | 0.0 | 0.0 | a |

**Supplementary Table S4.** Test results by analysis of variance (ANOVA) for visits and clinical measures by interaction category during the first 60 days of treatment. *P*-values represent the overall effect of interaction category on cumulative visits and overall changes in clinical measures during approximately the first 60 days of treatment (the first available weekly observation ending on or after day 60 was used; when follow-up ended before day 60, the last available observation was used). Significance levels are indicated as follows: *P* < 0.05 (*), *P* < 0.01 (**), and *P* < 0.001 (***).

| Variable | Measure type | df | ANOVA F-value for interaction groups | ANOVA P-value for interaction groups | Sig. |
|---|---|---|---|---|---|
| Number of visits | 60-Day Total | 3104 | 53.2 | <0.001 | *** |
| DOCS Severity | Overall Change | 2787 | 4.4 | 0.004 | ** |
| Q-LES-Q Total | Overall Change | 2660 | 6.1 | <0.001 | *** |
| WHODAS Total | Overall Change | 2668 | 0.4 | 0.763 | ns |

**Supplementary Table S5.** Top 30 features contributing to the prediction of treatment adherence. Features are ordered by mean absolute SHAP value, which represents the average magnitude of each feature’s contribution across patients, regardless of direction. Mean signed SHAP values represent each feature’s average directional contribution to the predicted number of completed therapy sessions relative to the model’s expected prediction. Positive values indicate contributions toward a greater predicted number of sessions within the first 17 weeks after the first completed therapy session and therefore higher predicted adherence, whereas negative values indicate contributions toward fewer predicted sessions and lower predicted adherence.

| Model feature | Mean absolute SHAP value | Mean SHAP value |
|---|---|---|
| Therapist’s cumulative number of patients treated who achieved their specified treatment goal †‡ | 0.64 | 0.000 |
| Interaction between number of visits* and patient age group | 0.59 | 0.002 |
| Number of app opens* | 0.58 | 0.009 |
| Appointment sequence number (total number of treatment sessions delivered in the network across all NOCD patients at the time of the patient’s final early-treatment session) † | 0.52 | 0.013 |
| Number of session ratings given by the patient* | 0.43 | −0.035 |
| Number of DIAMOND assessments completed* | 0.39 | −0.020 |
| Consecutive completed-appointment streak† | 0.39 | −0.004 |
| Patient paid by insurance | 0.38 | −0.069 |
| Unreported patient gender | 0.37 | −0.003 |
| DOCS severity score† | 0.35 | −0.005 |
| Number of completed visits* | 0.35 | 0.006 |
| Number of session ratings given by the patient† | 0.28 | 0.004 |
| Number of app or community posts before therapy started | 0.28 | 0.011 |
| Number of completed visits† | 0.24 | −0.001 |
| Therapist’s patient discharge count§ | 0.24 | 0.002 |
| Therapist’s weekly average unadjusted work hours† | 0.24 | 0.006 |
| Interaction between number of visits and U.S. residence* | 0.22 | 0.007 |
| Number of days since the previous therapy session† | 0.20 | −0.005 |
| Therapist cumulative rating† | 0.20 | 0.023 |
| Average improvement in DIAMOND functional score† | 0.20 | −0.002 |
| Patient age at the start of therapy | 0.19 | 0.000 |
| Therapist’s adjusted work hours† | 0.18 | −0.012 |
| Number of canceled appointments* | 0.17 | 0.000 |
| Number of app or community posts* | 0.16 | −0.013 |
| Ratio of therapist experience hours to employment duration § | 0.16 | 0.009 |
| Therapist employment tenure at the patient’s first appointment, in days§ | 0.15 | −0.023 |
| Percentage of the therapist’s patients assigned to the recommended session frequency§ | 0.15 | 0.003 |
| Minimum weekly hours required to meet the therapist’s internal workload goal§ | 0.14 | 0.005 |
| Therapist’s projected performance toward the next-week internal scheduling goal§ | 0.14 | 0.003 |
| Therapist’s patient retention rate for the internal long-term retention goal§ | 0.13 | −0.003 |

Note. Features without a symbol were measured at baseline, before therapy, or at the first appointment. Mean SHAP represents the average signed contribution of a feature to the predicted number of completed visits, whereas mean absolute SHAP represents the average magnitude of that contribution regardless of direction.
\*Cumulative measure calculated from the beginning through the end of the early-treatment observation period (3 weeks).
†Measure obtained from the patient’s final weekly record within the early-treatment observation period (the third week after the first visit)
§ Therapist-related measure obtained at the start of the patient’s treatment with the therapist.
‡Throughout the table, “therapist” refers to the therapist who treated the patient.

**Supplementary Table S6.**
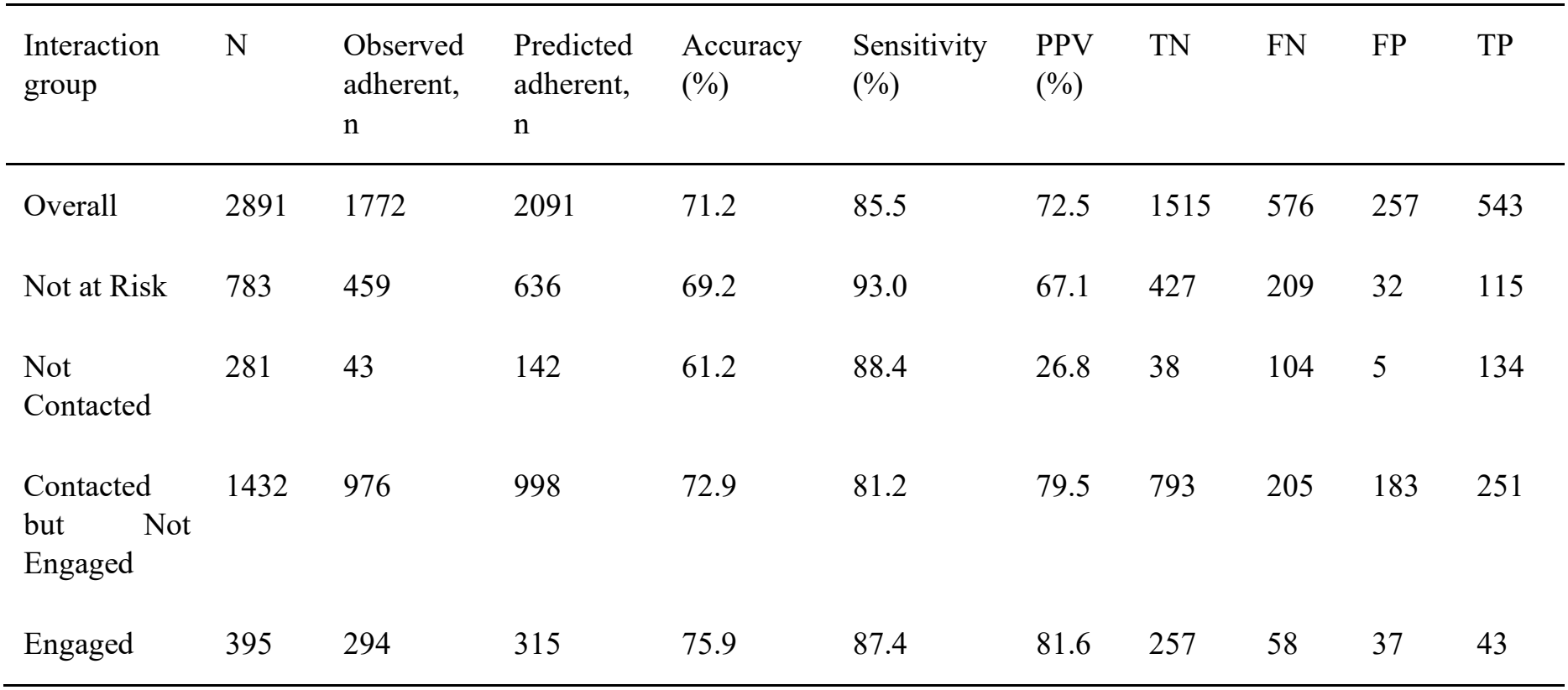
Model classification performance in the response evaluation sample. Adherence was defined as at least 12 completed treatment sessions within 119 days of the first appointment and was treated as the negative class. Continuous session predictions were classified using the same threshold. Accuracy, sensitivity (recall), and positive predictive value (precision) are percentages. TP, true positive; FP, false positive; FN, false negative; TN, true negative. FP denotes predicted nonadherence with observed adherence; FN denotes predicted adherence with observed nonadherence. The analysis included 2,891 of 3,108 cohort members; 217 members, all from the Not at Risk group, lacked reconstructed feature rows and were excluded. Outcomes were observed after outreach, and pooled metrics describe this selected sample.

| Interaction group | N | Observed adherent, n | Predicted adherent, n | Accuracy (%) | Sensitivity (%) | PPV (%) | TN | FN | FP | TP |
|---|---|---|---|---|---|---|---|---|---|---|
| Overall | 2891 | 1772 | 2091 | 71.2 | 85.5 | 72.5 | 1515 | 576 | 257 | 543 |
| Not at Risk | 783 | 459 | 636 | 69.2 | 93.0 | 67.1 | 427 | 209 | 32 | 115 |
| Not Contacted | 281 | 43 | 142 | 61.2 | 88.4 | 26.8 | 38 | 104 | 5 | 134 |
| Contacted but Not Engaged | 1432 | 976 | 998 | 72.9 | 81.2 | 79.5 | 793 | 205 | 183 | 251 |
| Engaged | 395 | 294 | 315 | 75.9 | 87.4 | 81.6 | 257 | 58 | 37 | 43 |

